# Use of a Polyherbal Nutraceutical Formulation (Vernolac) for Quality-of-Life Improvement Among Cancer Patients in Sri Lanka: A Cross-Sectional Descriptive Study

**DOI:** 10.64898/2026.12.19.26371028

**Authors:** L.B.L. Prabodha, I. Illayeperuma, R.V.C. Madhushani, M.B. Samarawickrama, S.A.C.K. Subashinghe, Umendra Jayasundara, Sandani De Vass Gunawardane, Shalini Kaushalya Wijerathne, W.M.M.T. Wickramasinghe, Keshiah A. Fernandez, Sameera R. Samarakoon

## Abstract

Vernolac is a polyherbal nutraceutical capsule currently available on the Sri Lankan market to improve the quality of life among cancer patients. It contains *Vernonia zeylanica*, *Nigella sativa*, *Hemidesmus indicus*, *Smilax glabra* and *Leucas zeylanica*. The patterns of Vernolac use and patient-reported experiences have not previously been investigated or reported in the published literature. Therefore, this descriptive cross-sectional study assessed the experience, satisfaction and perceived outcomes of 400 past and current users in Sri Lanka, selected by systematic random sampling and interviewed in Sinhala or English using a structured telephone questionnaire. Nearly all respondents (97.4%) had initiated conventional cancer treatment, indicating that Vernolac was predominantly used as a complementary product alongside standard cancer care, serving as an adjunct rather than an alternative to conventional treatment. Improvement in quality of life was reported by 85.00%, improvement in treatment-related symptoms by 58.50% and improvement in cancer-related symptoms by 47.02%. Compared within the same respondents, relief of treatment-related symptoms was reported significantly more often than relief of cancer-related symptoms, and this ordering held across surgery, radiotherapy and chemotherapy. This contrasted with respondents’ expectations at the time of initiation, as relief of cancer-related symptoms was the most commonly anticipated benefit but the least frequently reported outcome. Reported improvement peaked between three and six months of use, and the improvements described centered on psychological status, nutritional status, appetite and body aches. The observed pattern is consistent with the use of Vernolac as a supportive adjunct to conventional cancer treatment, alleviating the burden associated with cancer therapy rather than treating the underlying disease.

## 1. Introduction

Cancer remains a major global public health challenge, contributing substantially to morbidity and mortality worldwide [1,2]. Despite advances in early detection, surgery, chemotherapy, radiotherapy, immunotherapy, and targeted therapies, cancer treatment continues to present considerable challenges, including treatment-related adverse effects, disease recurrence, and the substantial physical and psychological burden experienced by patients [3,4]. In this context, complementary and alternative medicine (CAM), particularly traditional and herbal medicine, has gained considerable attention among individuals living with cancer [5–8]. Herbal products are frequently considered alongside conventional cancer treatments, driven by various factors, including cultural beliefs, traditional healthcare practices, perceived therapeutic benefits, and the desire to improve general well-being and manage treatment-associated symptoms [9–11].

CAM is widely used alongside conventional cancer care. Previous studies place its prevalence among cancer patients between 31.4% and 51% [12–14], and in a nationally representative United States survey, 29.3% of CAM users had not told their physician [15]. In Sri Lanka, 67.4% of 500 cancer patients surveyed used at least one traditional or complementary therapy alongside biomedicine [16].

Vernolac is a polyherbal nutraceutical capsule manufactured by Fadna Life Sciences (Pvt) Ltd (106/6B, Araliya Uyana, Depanama, Pannipitiya, Sri Lanka) and currently available in the Sri Lankan market for use in cancer management. It contains five plants: *Vernonia zeylanica* (aerial parts), *Nigella sativa* (seeds), *Hemidesmus indicus* (roots), *Smilax glabra* (rhizome) and *Leucas zeylanica* (aerial parts) [17–19]. The formula builds on a decoction of *N. sativa*, *H. indicus* and *S. glabra* that a family of Ayurvedic physicians in Sri Lanka has used for generations in cancer; *V. zeylanica* and *L. zeylanica* were added in Vernolac [17–26]. It is marketed to support anticancer activity, reduce oxidative stress and improve well-being during long-term treatment, and is used alongside conventional therapy [17–19].

A supercritical CO₂ extract of Vernolac reduced the viability of NTERA-2 cl.D1 cancer stem cell-like cells (IC50 41.12 µg/mL at 48 h). It induced apoptosis and oxidative stress, raised *TP53* expression and lowered *mTOR* and *BIRC5* (Survivin) expression, while non-cancerous MCF-10A cells were far less sensitive (IC_50_ 1,075 µg/mL) [17]. A network pharmacology study predicted that its phytochemicals, including vernolactone, thymoquinone, quercetin and α-hederin, act on apoptosis, inflammation, oxidative stress and proliferation pathways, and cell-line assays showed selective antiproliferative activity [18]. In Wistar rats, a single 2,000 mg/kg dose caused no deaths, and 28-day dosing up to 660 mg/kg/day produced no clinical toxicity, although the liver may be a target organ at overdose [19].

Although previous investigations have explored the biological activities and preclinical effects of Vernolac, understanding its use in the context of cancer care also requires evidence from individuals who use the product. In particular, documenting patients’ experiences can provide valuable information on the circumstances surrounding its use, including the reasons for choosing Vernolac, duration and patterns of use, perceived benefits, and experiences of use alongside conventional cancer treatments. Such information is especially relevant given the increasing recognition of CAM use among people with cancer and the importance of open communication between patients and healthcare professionals regarding complementary products. However, the experiences and patterns of Vernolac use among individuals affected by cancer have not yet been characterized in published clinical research.

To address this gap, a survey was conducted involving 400 individuals in Sri Lanka who used or purchased Vernolac in connection with cancer. The present study aimed to characterize respondent demographics and patterns of Vernolac use, explore self-reported quality of life and symptom-related outcomes, and identify the sources of information and recommendations that influenced its use.

## 2. Methodology

### 2.1 Study Design and Setting

A descriptive cross-sectional study was conducted among past and current users of Q of L Vernolac capsules in Sri Lanka. Data were collected remotely through structured telephone interviews. Interviews were conducted by pre-intern medical graduates serving as demonstrators in the Department of Anatomy, Faculty of Medicine, University of Ruhuna, under the supervision of the principal investigator. No clinical examination, diagnosis or medical interpretation was undertaken; the role of the interviewers was limited to recording user-reported experience, satisfaction and perceived outcomes using a standardized questionnaire. Data collection was carried out in December 2025, in accordance with the schedule set out in the approved protocol.

### 2.2 Study Population and Eligibility

Participants were past and current users of the product who were reachable by telephone. Eligibility criteria were applied as follows.

Inclusion criteria: aged 18 years or above; currently using the product, or having used it for a minimum of one month within the preceding six months; able to understand Sinhala or English; and able to provide verbal consent.

Exclusion criteria: cognitive impairment, communication difficulty or severe illness preventing informed consent or reliable response; refusal of consent; inability to speak Sinhala or English; and instances in which the person answering the telephone was not the product user.

Because interviews were conducted only in Sinhala and English, consumers who speak neither language could not be included. The study population is therefore restricted to Sinhala-speaking and English-speaking users, and the findings should not be generalized to the entire consumer base.

Four of the 400 participants whose records were analyzed reported a usage duration of less than one month, below the stated minimum. These records were retained in the analyzed dataset and are reported within the shortest usage-duration category.

### 2.3 Sample size

The sample size was calculated using the formula of Lwanga and Lemeshow (1991):

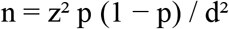

where z is the value corresponding to a significance level of 0.05 (1.96), p is the estimated population proportion of the characteristic of interest, and d is the absolute precision. An estimated population proportion of 0.5 was adopted as a conservative value in the absence of prior information on the proportion of the characteristic of interest, since it yields the maximum sample size required for a given precision and confidence level. With a 95% confidence level and a 5% margin of error, the required sample size was 384 participants.

A total of 400 participants were recruited and analyzed, exceeding the calculated minimum of 384.

### 2.4 Sampling

A database of 7,700 consumers held by the commercial partner served as the sampling frame. Records were numbered sequentially and participants were selected by systematic sampling, in which one participant from every 15 consecutive entries was considered for selection, with a random number generator applied to the selection, until the required sample size was reached. Only the number of records needed to meet the calculated sample size was recruited.

### 2.5 Data collection instrument

A structured questionnaire was administered in Sinhala or English according to participant preference. The instrument comprised four sections.

A. Demographic data: province, age group, gender, ethnicity, monthly family income, marital status and buying role.
B. Clinical history: reason for use, cancer type, stage, date and age at diagnosis, date conventional treatment commenced, and treatment modality.
C. Consumer history: date the product was started, expectation at initiation, source of recommendation, whether use began willingly, current use status, duration of use, willingness to continue and reasons for unwillingness.
D. Consumer response: relief of cancer-related or treatment-related symptoms, side effects, change in medical reports or test results, likelihood of recommending the product on a scale of 0 to 10, prior familiarity with the product and brand, overall satisfaction on a scale of 0 to 10, ease of obtaining the product, and open suggestions.

The questionnaire was pre-tested on 10 healthy individuals who met the eligibility criteria.

### 2.6 Data collection procedure

Participants were contacted by telephone and the purpose of the study was explained. Verbal consent was obtained before the interview began. Each interview lasted approximately 10 to 15 minutes. Responses were recorded on pre-designed data sheets, and calls were audio-recorded with prior consent and stored on an external drive accessible only to the research team. Participants were informed that the study did not involve medical assessment and did not replace clinical care.

### 2.7 Variables and analytical populations

The analyzed dataset comprised 400 questionnaire records containing 40 variables covering sociodemographic characteristics, clinical information, product usage behavior, perceived health outcomes, satisfaction and recommendation intentions.

Because several items were conditional on earlier responses, conditional-response validation was carried out and three analytical populations were defined. The general consumer population comprised all 400 respondents and was used for demographic, usage, satisfaction and recommendation analyses. The cancer population comprised the 302 respondents who reported a cancer diagnosis and was used for analyses of cancer-related symptom improvement. The treated population comprised the 294 respondents who reported having commenced conventional medical treatment and was used for analyses of treatment-related symptom improvement. The paired analytical population used for the within-subject comparison of the two symptom outcomes comprised the 294 respondents for whom both outcomes were recorded.

Outcome variables were analyzed as follows. Perceived quality-of-life improvement, cancer-related symptom improvement, treatment-related symptom improvement, improvement in medical reports or test results, and occurrence of adverse effects were each analyzed as binary variables. The nature of any reported improvement was analyzed as a multiple-response categorical variable, in which a respondent could be recorded under more than one category, with percentages calculated over the 335 respondents for whom a categorizable response was recorded; percentages therefore do not sum to 100. Likelihood of recommending the product and overall satisfaction were analyzed as ordinal scores from 0 to 10. Usage duration was analyzed both as a continuous variable in months and in five categories.

Explanatory variables comprised province, age group, gender, ethnicity, monthly family income, marital status, buying role, reason for use, cancer type, cancer stage, treatment modality, expectation at initiation, source of recommendation, whether use began willingly, usage status, usage duration, prior brand awareness and purchasing accessibility.

### 2.8 Statistical analysis

Data preparation and statistical analysis were conducted in Python within Google Colab using pandas, NumPy, SciPy, statsmodels, scikit-learn and Matplotlib. Before analysis the dataset underwent data cleaning, variable recoding, duplicate checking, missing-value assessment, conditional-response validation and analytical population classification. Separate analytical populations were established for general consumer experience, cancer-related symptoms and conventional treatment-related symptoms in order to improve the appropriateness of statistical comparisons.

Descriptive statistics comprised frequencies, valid percentages, means, medians, standard deviations, interquartile ranges and Wilson 95% confidence intervals for binary proportions.

Inferential analyses used Pearson’s chi-square test for categorical associations, Fisher’s exact test for sparse two-by-two tables, conditional Monte Carlo permutation tests for sparse larger tables, the Mann-Whitney U test for numerical outcomes across two groups, the Kruskal-Wallis test for numerical outcomes across more than two groups, Spearman’s rank correlation, McNemar’s exact test for paired binary outcomes, and Cohen’s kappa for agreement between paired outcomes. Effect sizes were reported as Cramér’s V and bias-corrected Cramér’s V for categorical associations, rank-biserial correlation for rank comparisons, epsilon-squared for Kruskal-Wallis tests, and odds ratios and prevalence ratios for binary comparisons.

Multivariable logistic regression and modified Poisson regression with robust standard errors were used to examine adjusted associations. Benjamini-Hochberg false discovery rate correction and Holm adjustment were applied to control for multiple testing, with a significance threshold of 0.05. Sensitivity analyses, variance inflation factors, ROC-AUC, Brier scores and calibration assessment were used to evaluate the consistency and limitations of the findings.

### 2.9 Ethical considerations

The study protocol was reviewed and approved by the Ethics Review Committee of the Faculty of Medicine, University of Ruhuna (protocol number 2025/P/091).

Written informed consent was impractical because participants were interviewed remotely, and verbal consent was therefore obtained over the telephone after the purpose, procedures, duration and potential risks and benefits of the study had been explained. Participation was entirely voluntary. Participants were free to decline any question and to discontinue the interview at any point without giving a reason.

The study posed minimal risk. All responses were anonymized and no names or identifiers appear in any report. Only the research team had access to identifiable information, which was stored on a password-protected computer system, and the data will be discarded one year after publication.

Any adverse effects reported by participants in relation to the product were to be communicated to the manufacturer, to the National Medicines Regulatory Authority and its adverse drug reaction collecting centre, and to the Ethics Review Committee that approved.

Contact details were supplied by the commercial partner only for consumers who had given prior consent for their information to be shared with third parties for research purposes, and documentary confirmation of that consent was provided by the commercial partner. No contact information belonging to non-consenting individuals was transferred.

## 3. Results

### 3.1 Respondent Characteristics

A total of 400 completed responses were analyzed. Respondents were drawn predominantly from Western Province (173, 43.2%), were aged 51-70 years (192, 48.0%), female (219, 54.8%), Sinhalese (321, 80.2%) and married (323, 80.8%). Just over half were purchasing the product for their own use (224 of 399, 56.1%), while the remaining 175 (43.9%) were purchasing on behalf of another person, most commonly as a donation (107, 26.8%). Demographic characteristics are summarized in Table 1.

**Table 1.**
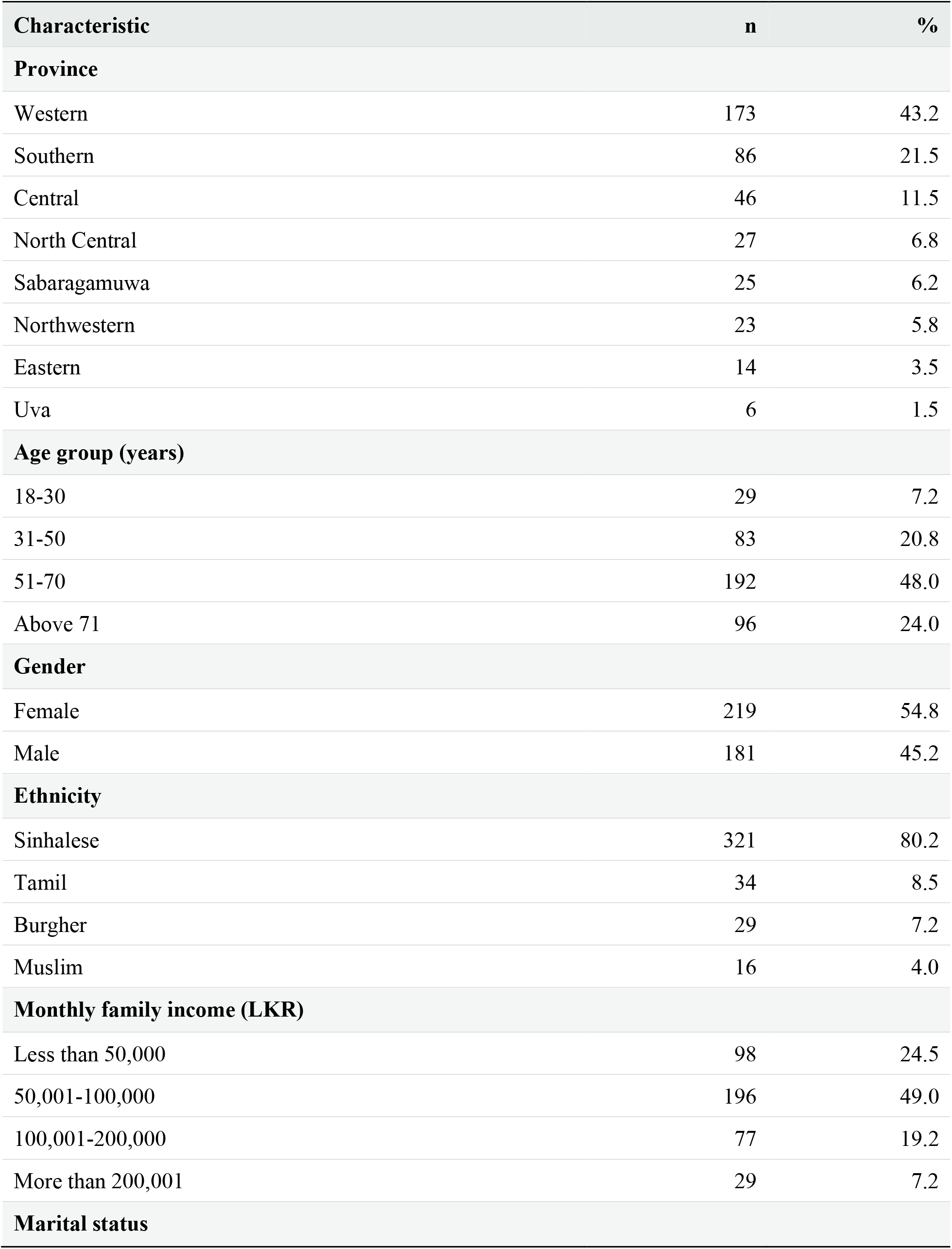
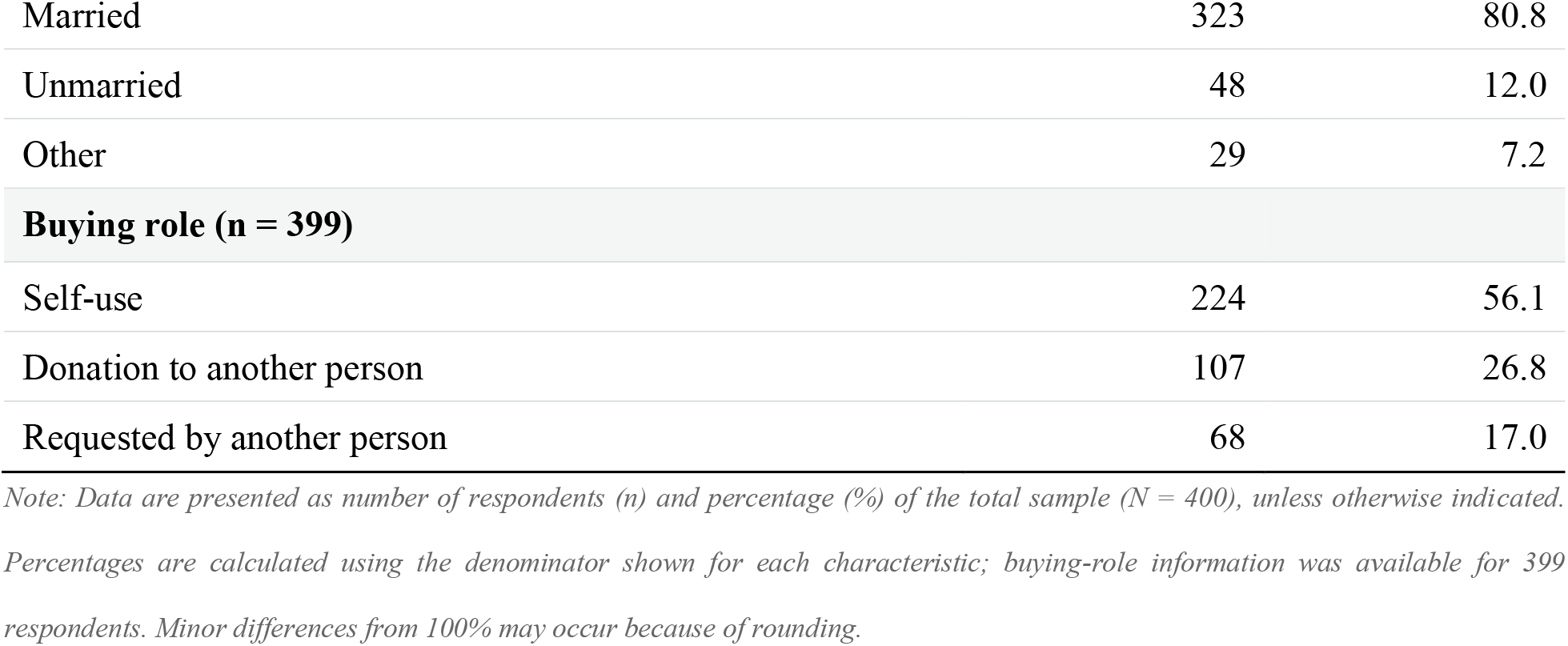
Demographic characteristics of respondents (N = 400).

Among the 271 respondents with available cancer-stage information, 184 (67.9%) were classified as having early-stage disease and 44 (16.2%) as having late-stage disease. Stage was recorded as unknown for 38 respondents (14.0%) and not specified for five (1.8%). Among the 309 respondents with available treatment-status information, 301 (97.4%) had started conventional medical treatment and eight (2.6%) had not. The modalities reported most frequently were surgery (186 selections), radiotherapy (98) and chemotherapy (93). Median age at diagnosis was 61.0 years, median time since diagnosis 7.0 months and median time since the start of medical treatment 5.0 months. These data establish that most respondents with available information had commenced conventional treatment, but do not establish whether treatment overlapped with Vernolac use (Table 2).

**Table 2.** Clinical characteristics of respondents.

| **Characteristic** | **n** | **%** |
|---|---|---|
| **Cancer stage (n = 271)** |  |  |
| Early | 184 | 67.9 |
| Late | 44 | 16.2 |
| Unknown | 38 | 14.0 |
| Not specified | 5 | 1.8 |
| **Conventional treatment status (n = 309)** |  |  |
| Treatment started | 301 | 97.4 |
| Treatment not started | 8 | 2.6 |
| **Treatment modality** |  |  |
| Surgery | 186 | n/a |
| Radiotherapy | 98 | n/a |
| Chemotherapy | 93 | n/a |
| Palliative or other | 25 | n/a |
| **Clinical timing (median)** |  |  |
| Age at diagnosis | 61.0 years | n/a |
| Time since diagnosis | 7.0 months | n/a |
| Time since treatment started | 5.0 months | n/a |

*Note: Cancer-stage information was available for 271 respondents, while conventional-treatment status was available for 309 respondents; percentages in these sections use the stated denominators. Treatment-modality figures are reported selection counts and may include respondents reporting more than one modality; they do not establish that a modality was ongoing during Vernolac use. Clinical timing values are medians; n/a indicates that a percentage was not calculated or was not applicable. The timing of conventional treatment in relation to Vernolac use was not established.*

### 3.2 Patterns of Product Use

Mean reported usage duration was 7.83 months (SD 8.38; median 6, interquartile range 4-8; range 0-60). At the time of the survey, 134 of the 394 respondents with a valid usage status (34.01%) were current users and 260 (65.99%) were past users; among past users, 206 (79.23%) reported willingness to use the product again. Combining usage status with stated future intention divided the sample into four segments: 125 current users intending to continue, 206 past users willing to resume, 54 past users unwilling to resume and 9 current users not intending to continue. Perceived effectiveness was the most frequently cited reason for continuing (233 of 328, 71.04%) and high cost the leading reason for discontinuation (34 of 53, 64.15%). Adverse effects of any kind were reported by 14 respondents (3.50%). Usage duration was recorded both numerically and categorically, and the two agreed in approximately 97% of comparable records, with 12 inconsistent records. Patterns of use are summarized in Table 3.

**Table 3.** Patterns of product use.

| **Measure** | **Value** |
|---|---|
| **Usage duration** |  |
| Mean (SD) | 7.83 (8.38) months |
| Median (IQR) | 6 (4-8) months |
| Range | 0-60 months |
| **Usage duration category (n = 400)** |  |
| Less than 1 month | 4 (1.00%) |
| 1-3 months | 67 (16.75%) |
| More than 3-6 months | 191 (47.75%) |
| More than 6-12 months | 104 (26.00%) |
| More than 12 months | 34 (8.50%) |
| **Usage status (n = 394)** |  |
| Current user | 134 (34.01%) |
| Past user | 260 (65.99%) |
| Past users willing to resume | 206 of 260 (79.23%) |
| **Most frequent reasons given** |  |
| Continuing: perceived effectiveness | 233 of 328 (71.04%) |
| Continuing: trust in the product | 195 of 328 (59.45%) |
| Discontinuing: high cost | 34 of 53 (64.15%) |
| Purchasing barrier: not available in pharmacies | 174 of 202 (86.14%) |
| Purchasing barrier: available online only | 109 of 202 (53.96%) |
| Reported adverse effects | 14 of 400 (3.50%) |

*Note: Usage-duration summaries are based on the recorded duration variable; categorical duration is shown for all 400 respondents, whereas current/past usage status was available for 394. Reasons for continuing, discontinuing and purchasing barriers are based on respondents for whom the relevant item was applicable/answered (denominators shown). These reason categories may be multiple-response items and therefore percentages need not sum to 100%. Reported adverse effects are respondent-reported and are not a clinical safety assessment.*

### 3.3 Expectations at Initiation Compared with Reported Outcomes

Respondents were asked at initiation what they expected from the product. Management of cancer-related symptoms was the most common expectation (278 of 388, 71.65%), followed equally by management of treatment-related symptoms and tumor reduction (171 each, 44.07%). The subsequently reported outcomes can be described alongside these expectations, but the measures have different available denominators and do not permit assessment of individual-level expectation fulfilment (Table 4). Cancer-related symptom improvement was reported by 47.02% of respondents with available data, compared with an initial expectation of 71.65%; treatment-related symptom improvement was reported by 58.50%, compared with an initial expectation of 44.07%.

**Table 4.** Expectations at initiation compared with subsequently reported outcomes.

| **Domain** | **Expected at initiation (n = 388)** | **Subsequently reported** |
|---|---|---|
| Management of cancer-related symptoms | 278 (71.65%) | 142 of 302 (47.02%) |
| Management of treatment-related symptoms | 171 (44.07%) | 172 of 294 (58.50%) |
| Tumor reduction | 171 (44.07%) | 100 of 335 described (29.85%) |
| Other intended outcomes | 109 (28.09%) | n/a |

*Note: Initial expectations are based on 388 respondents with available responses. Subsequently reported symptom outcomes use their respective available denominators (302 for cancer-related symptoms and 294 for treatment-related symptoms); respondent-described tumour-size reduction is based on 335 categorizable descriptions. These are descriptive comparisons across measures with different denominators and do not represent within-person expectation fulfilment. n/a indicates that a directly comparable subsequent outcome was not available.*

### 3.4 Cancer-Related and Treatment-Related Symptom Improvement

Improvement in cancer-related symptoms was reported by 142 of the 302 respondents with available cancer-related symptom data (47.02%, 95% CI 41.46-52.65), while improvement in treatment-related symptoms was reported by 172 of the 294 respondents included in the treatment-related symptom analysis (58.50%, 95% CI 52.80-63.99). The eligibility basis for the treatment-related symptom denominator should be interpreted according to the survey coding and analysis dataset; the paired analysis included the 294 respondents with responses available for both symptom domains. In that paired group, 109 (37.07%) reported improvement in both domains, 63 (21.43%) in treatment-related symptoms only, 33 (11.22%) in cancer-related symptoms only and 89 (30.27%) in neither, giving 205 respondents (69.73%, 95% CI 64.25-74.70) reporting improvement in at least one domain. Primary outcomes across all four research objectives are summarized in Table 5.

**Table 5.** Primary self-reported outcomes.

| **Outcome** | **n / N** | **%** | **95% CI** |
|---|---|---|---|
| QOL improvement | 340 / 400 | 85.00 | 81.17-88.17 |
| Treatment-related symptom improvement | 172 / 294 | 58.50 | 52.80-63.99 |
| Cancer-related symptom improvement | 142 / 302 | 47.02 | 41.46-52.65 |
| Improvement in at least one symptom domain | 205 / 294 | 69.73 | 64.25-74.70 |
| External recommendation source | 249 / 398 | 62.56 | n/a |
| Willingness to recommend to others | 353 / 400 | 88.25 | 84.72-91.05 |

*Note: Values are presented as n/N, percentage and 95% confidence interval (CI). Denominators differ by outcome according to the number of respondents with available data. Treatment-related and cancer-related symptom improvement are separate self-reported outcomes; improvement in at least one domain is based on the paired group of 294 respondents. External recommendation source refers to respondents identifying an external source rather than their own decision. QOL denotes the survey’s respondent-reported QOL-improvement measure; it should not be interpreted as a validated or independently assessed clinical outcome. n/a indicates that a confidence interval was not reported/calculated for that measure.*

**Figure 1.**
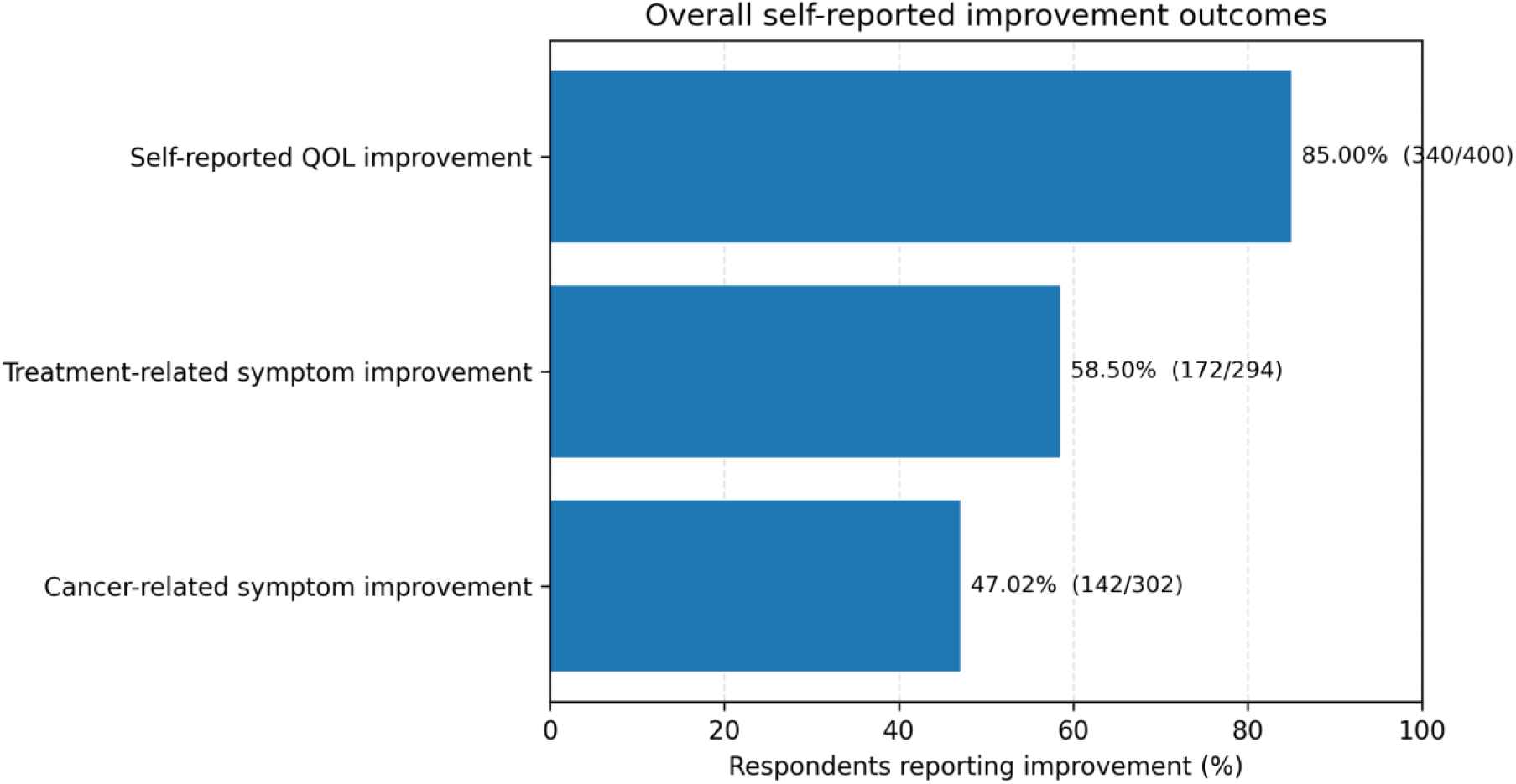
Overall self-reported quality-of-life and symptom improvement among Vernolac users. Bars show the proportion reporting improvement in quality of life (QOL), treatment-related symptoms and cancer-related symptoms, with the corresponding numerator and denominator. Denominators differ according to the availability and applicability of responses for each outcome. QOL was respondent-reported and was not measured using a validated instrument.

Because both questions were answered by the same 294 respondents, the two proportions were compared directly rather than as independent groups. McNemar’s exact test indicated a statistically significant difference between the paired proportions (Table 6). Treatment-related symptom improvement was reported 10.20 percentage points more frequently than cancer-related symptom improvement (bootstrap 95% CI 4.08-16.67 percentage points). Of the 96 discordant responses, 63 reported improvement in treatment-related symptoms alone and 33 in cancer-related symptoms alone, giving a matched odds ratio of 1.909 (95% CI 1.234-3.004). Agreement between the two responses was limited beyond chance, with observed concordance of 67.35% and Cohen’s kappa of 0.351.

**Table 6.** Within-subject comparison and concordance of the two symptom outcomes (n = 294).

| **Measure** | **Result** |
|---|---|
| **Within-subject comparison (McNemar’s exact test)** |  |
| Paired respondents | 294 |
| Discordant responses | 96 |
| Treatment-related improvement only | 63 |
| Cancer-related improvement only | 33 |
| McNemar chi-square | 9.375 |
| Exact p-value | 0.002879 |
| Mid-p value | 0.0022 |
| Matched odds ratio (95% CI) | 1.909 (1.234-3.004) |
| **Association between the two domains** |  |
| Treatment-related improvement where cancer-related reported | 76.76% |
| Treatment-related improvement where cancer-related not reported | 41.45% |
| Odds ratio (95% CI) | 4.67 (2.81-7.74) |
| Prevalence ratio | 1.852 |
| Cramér’s V | 0.358 |
| **Agreement beyond chance** |  |
| Observed concordance | 67.35% |
| Cohen’s kappa | 0.351 |
| Positive concordance | 69.43% |
| Negative concordance | 64.96% |

*Note: The paired analysis includes 294 respondents with responses available for both symptom domains. Discordant responses are participants reporting improvement in one domain but not the other; McNemar’s exact test evaluates the difference between paired proportions using these discordant pairs. The matched odds ratio compares treatment-related-only with cancer-related-only responses. Cohen’s kappa describes agreement beyond chance; the observed kappa (0.351) indicates limited agreement beyond chance. These are self-reported outcomes and should not be interpreted as independently verified clinical responses.*

**Figure 2.**
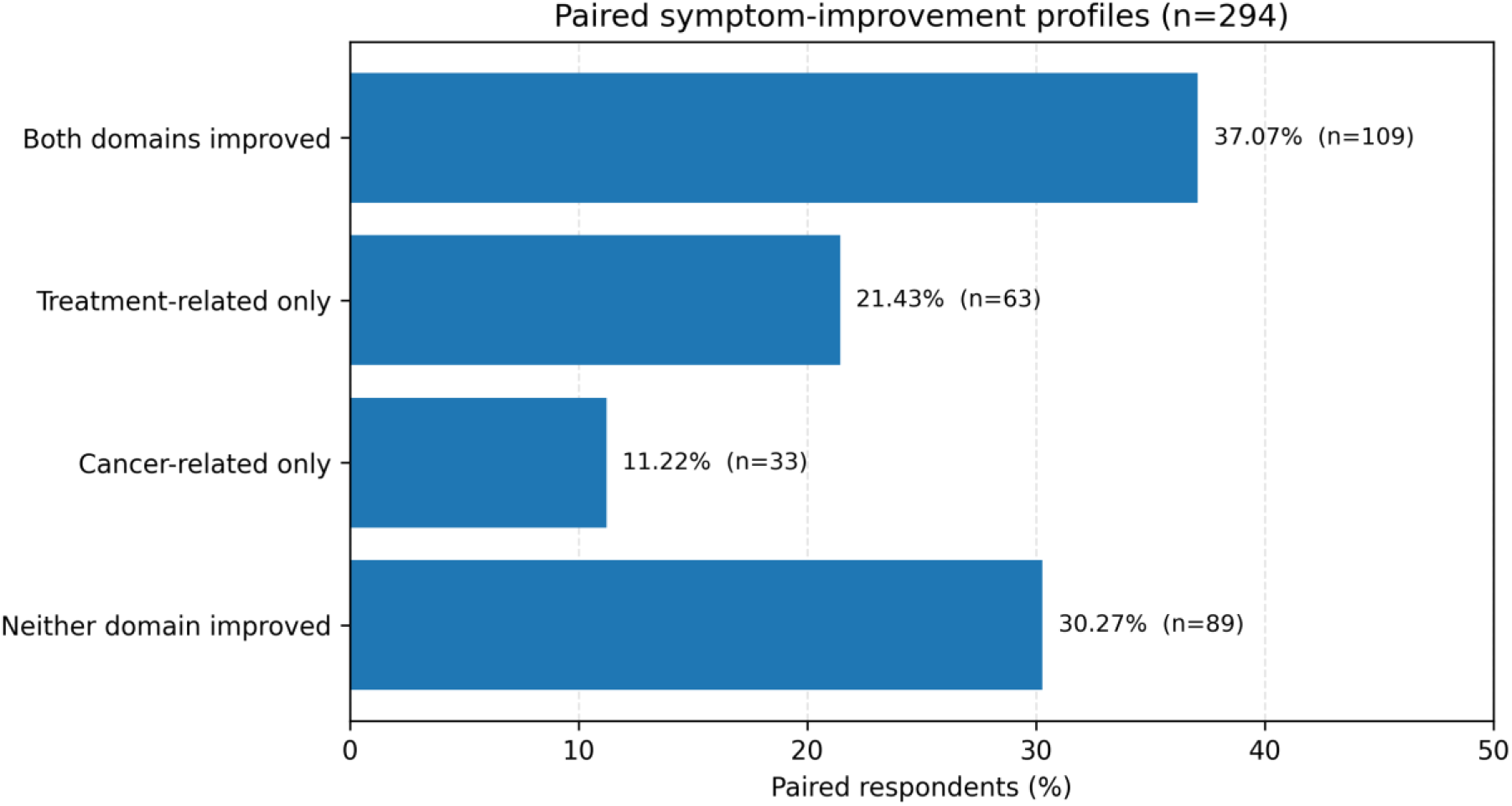
Paired profile of self-reported cancer-related and treatment-related symptom improvement among respondents with available data for both domains (n = 294). Respondents were classified as reporting improvement in both domains, treatment-related symptoms only, cancer-related symptoms only or neither domain. Treatment-related improvement was reported more frequently than cancer-related improvement in the paired comparison (matched odds ratio = 1.909, 95% CI: 1.234-3.004; exact McNemar p = 0.002879).

Both symptom outcomes varied significantly across usage-duration categories (Table 7). Reported cancer-related symptom improvement rose from 0 of 1 respondent using the product for less than one month and 29.09% at one to three months to a maximum of 56.71% at more than three to six months, before declining to 40.98% and 38.10% in the longer categories (adjusted p = 0.0059, Cramér’s V = 0.228). Treatment-related symptom improvement followed the same shape with a larger effect size, rising from 24.53% at one to three months to 72.84% at more than three to six months, then falling to 63.33% at six to twelve months and 16.67% beyond twelve months (adjusted p = 0.0004, Cramér’s V = 0.428). When duration was instead analyzed as a continuous variable neither domain reached significance (Mann-Whitney U = 12,297.5 and 11,144.0 respectively, both adjusted p = 0.3559), with a median usage duration of six months in both the improvement and non-improvement groups.

**Table 7.**
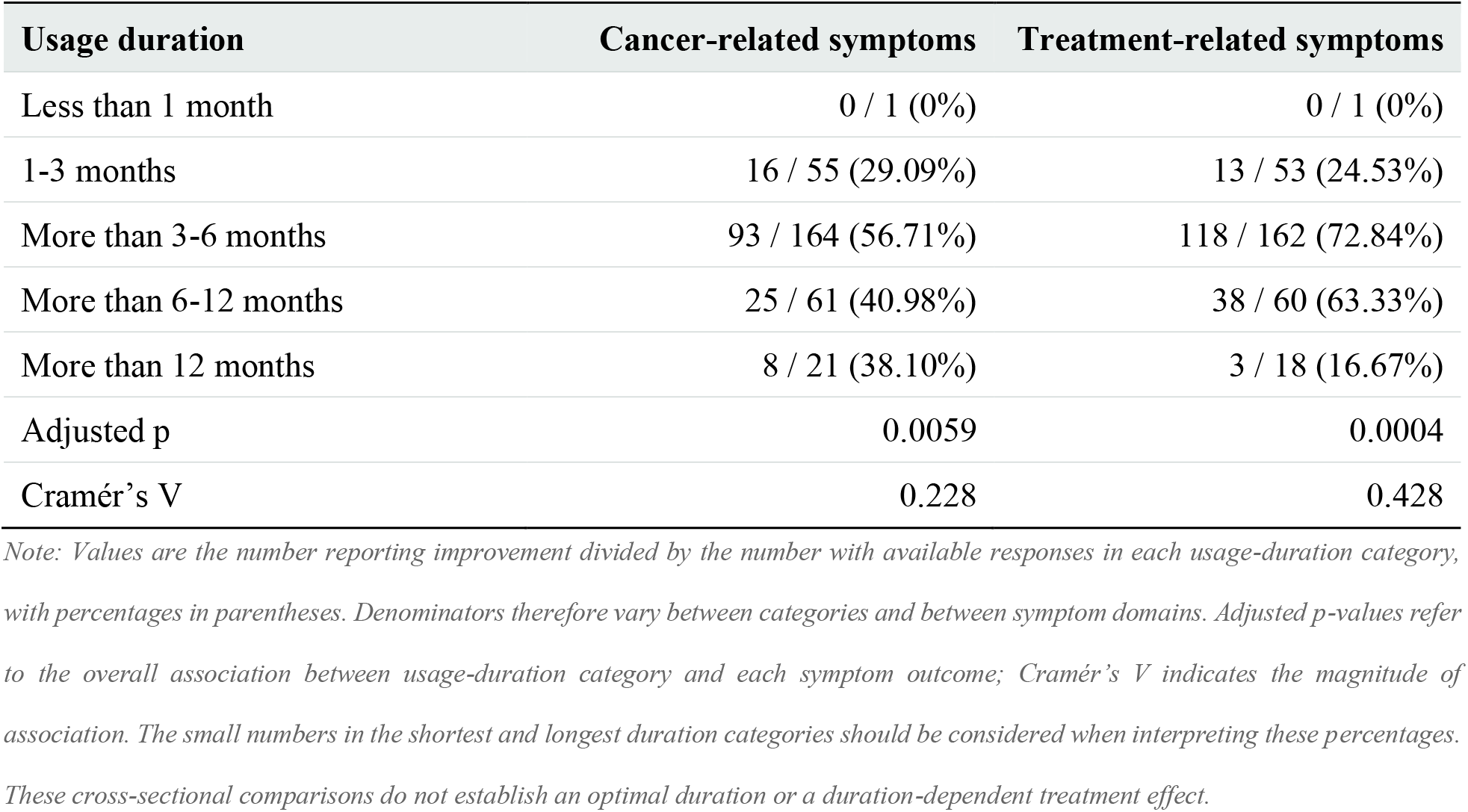
Symptom improvement by usage duration category.

Among respondents reporting each treatment modality, treatment-related symptom improvement was reported by 71.51% of those reporting surgery (n = 186), 65.31% of those reporting radiotherapy (n = 98) and 51.61% of those reporting chemotherapy (n = 93); the corresponding figures for cancer-related symptom improvement were 55.38%, 50.00% and 40.86%, respectively. The timing of these modalities in relation to Vernolac use was not established. Cancer stage was not significantly associated with either outcome (early versus late: 54.35% versus 38.64% for cancer-related symptoms, adjusted p = 0.1343; 66.48% versus 62.79% for treatment-related symptoms, adjusted p = 0.7117). Of the demographic variables, age group was associated with treatment-related symptom improvement (adjusted p = 0.0007, Cramér’s V = 0.266) but not cancer-related improvement (adjusted p = 0.6481); ethnicity was associated with both cancer-related (adjusted p = 0.0010) and treatment-related symptom improvement (adjusted p < 0.001). Gender, family income, province and marital status were not associated with either outcome.

Reported symptom improvement was associated with several other measures recorded in the survey (Table 8). Improvement in both symptom domains was significantly associated with respondents reporting improved medical reports or test results and with willingness to continue using the product. Cancer-related symptom improvement was also associated with overall product rating and recommendation intensity, whereas the corresponding association between treatment-related symptom improvement and recommendation intensity did not reach statistical significance after correction for multiple comparisons. The number of symptom domains reported as improved was positively correlated with overall product rating. Crude prevalence ratios for willingness to recommend were 1.243 for respondents reporting cancer-related symptom improvement versus those not reporting it, and 1.272 for treatment-related symptom improvement versus no improvement. Reported adverse effects were not significantly associated with either symptom outcome. These are observational associations and do not establish that symptom improvement caused stronger recommendation intentions or ratings.

**Table 8.** Associations of reported symptom improvement with other reported measures.

| **Association** | **Adjusted p** | **Effect size** |
|---|---|---|
| Cancer-related symptoms × medical report improvement | <0.001 | V = 0.322; PR = 1.588 |
| Treatment-related symptoms × medical report improvement | <0.001 | V = 0.282; PR = 1.520 |
| Cancer-related symptoms × continuation intention | <0.001 | V = 0.277 |
| Treatment-related symptoms × continuation intention | 0.0268 | V = 0.133 |
| Combined symptom profile × continuation intention | <0.001 | V = 0.300 |
| Cancer-related symptoms × overall product rating | <0.001 | rank-biserial 0.308 |
| Treatment-related symptoms × overall product rating | 0.0517 | rank-biserial 0.134 |
| Number of domains improved × overall product rating | 0.0001 | n/a (Spearman) |
| Cancer-related symptoms × recommendation intensity | 0.0155 | n/a |
| Treatment-related symptoms × recommendation intensity | 0.0734 | not significant |
| Cancer-related symptoms × reported adverse effects | 0.7269 | not significant |
| Treatment-related symptoms × reported adverse effects | 0.7269 | not significant |
| Crude prevalence ratio for willingness to recommend: cancer-related symptoms improved vs not | n/a | PR = 1.243 |
| Crude prevalence ratio for willingness to recommend: treatment-related symptoms improved vs not | n/a | PR = 1.272 |

*Note: This table summarizes associations between self-reported symptom improvement and other survey measures. Adjusted p-values account for the multiple comparisons described in the analysis. Cramér’s V and rank-biserial correlation are effect-size measures; PR denotes crude prevalence ratio for willingness to recommend (improvement group compared with no-improvement group). “Combined symptom profile” refers to the joint pattern across the two symptom domains. “Recommendation intensity” and “overall product rating” are respondent ratings. n/a indicates that an effect size or p-value was not reported/calculated for that comparison. Associations should not be interpreted as causal relationships.*

### 3.5 Self-Reported QOL

Three hundred and forty of 400 respondents (85.00%, 95% CI 81.17-88.17) reported an improvement in QOL. Respondents reporting improvement identified its nature from a set of improvement categories, selecting as many as applied; 335 respondents gave a categorizable response (Table 9). The categories recorded most frequently were psychological improvement (205, 61.19%), nutritional improvement (187, 55.82%), improved appetite (167, 49.85%) and reduced body aches (160, 47.76%). Respondent-described reduction in tumor size was recorded for 100 respondents (29.85%); this represents a respondent statement and not a measured tumor response.

**Table 9.** Categories of described QOL improvement (n = 335).

| **Category** | **n** | **%** |
|---|---|---|
| **Core categories** |  |  |
| Improved psychological status | 205 | 61.19 |
| Improved nutritional status | 187 | 55.82 |
| Improved appetite | 167 | 49.85 |
| Reduced body aches | 160 | 47.76 |
| **Other categories** |  |  |
| Reduced vomiting | 48 | 14.33 |
| Improved appearance | 41 | 12.24 |
| Other improvements | 24 | 7.16 |
| Reduced diarrhoea | 20 | 5.97 |
| **Recorded separately** |  |  |
| Described tumor-size reduction | 100 | 29.85 |

*Note: The denominator is 335 respondents who provided categorizable descriptions of perceived improvement. Categories were not mutually exclusive, so respondents could contribute to more than one category and percentages are not expected to sum to 100%. The four core categories were improved psychological status, improved nutritional status, improved appetite and reduced body aches. Tumor-size reduction is presented separately because it reflects respondent description rather than independently measured tumor response.*

**Figure 3.**
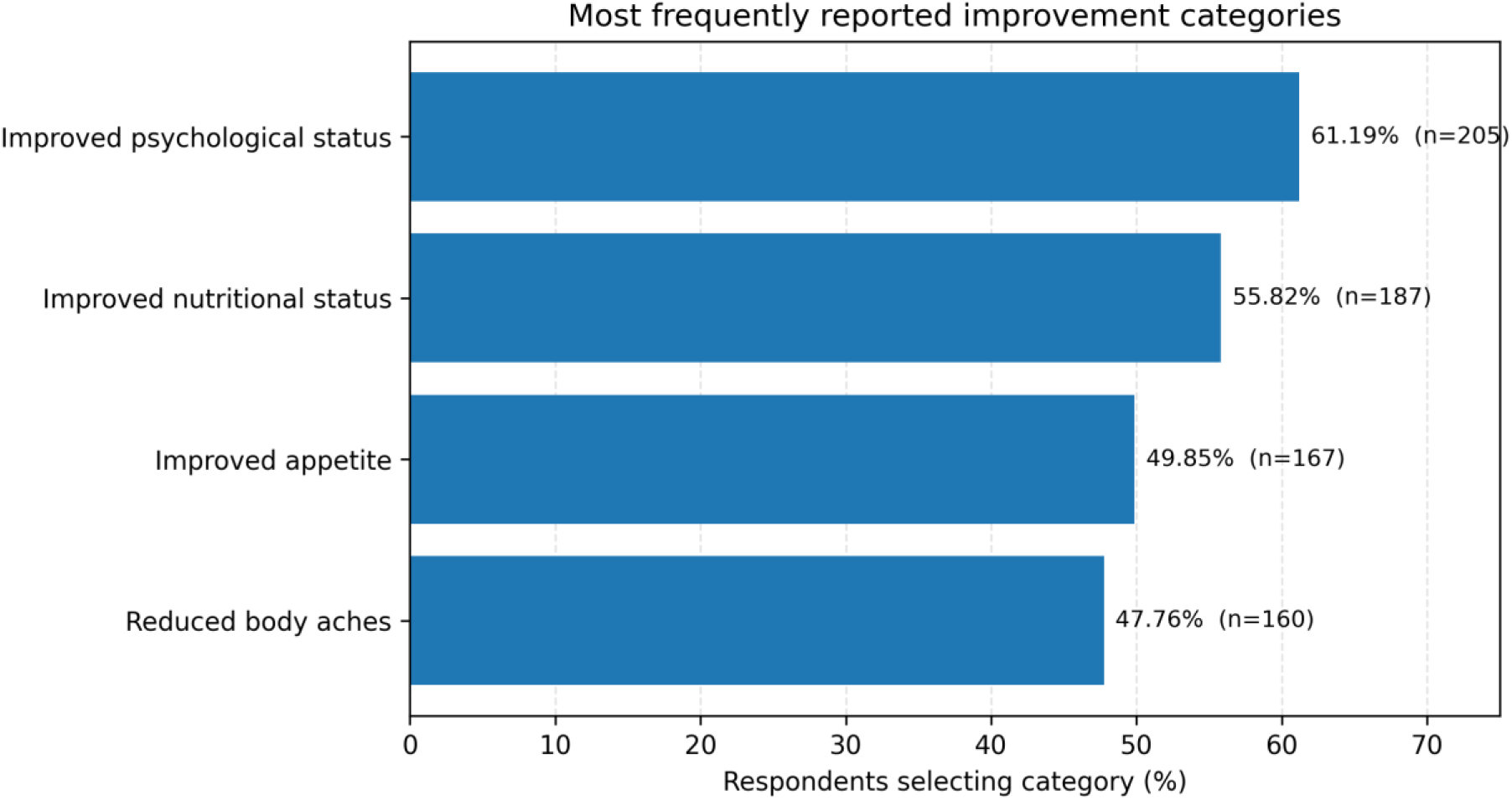
Categories of self-reported quality-of-life improvement among 335 respondents with categorizable descriptions. Bars show the number and percentage selecting each of the four core categories. Multiple responses were permitted; therefore, percentages do not sum to 100%. These categories represent respondent-reported experiences and were not independently verified clinical outcomes.

### 3.6 Physical and Psychological Dimensions of Reported Improvement

Four categories were treated as core in the analysis: improved psychological status, improved nutritional status, improved appetite and reduced body aches. One describes a psychological dimension and three describe physical dimensions. Psychological improvement was the most frequently described single category (205, 61.19%), exceeding any individual physical category, although each of the three physical categories was described by approximately half of respondents: improved nutritional status (187, 55.82%), improved appetite (167, 49.85%) and reduced body aches (160, 47.76%). Descriptions were typically multi-domain rather than confined to a single dimension (Table 10). Three hundred and one respondents (89.85%) described at least one core category, 225 (67.16%) described two or more and 146 (43.58%) described three or more, the most frequently recorded count being three (99, 29.55%). Of the five most frequent combinations, three paired psychological improvement with one or more nutritional or appetite categories, and one, reduced body aches alone, was purely physical and single-domain.

**Table 10.** Number and combination of core improvement categories described (n = 335).

| **Measure** | **n** | **%** |
|---|---|---|
| **Number of core categories described** |  |  |
| 0 | 34 | 10.15 |
| 1 | 76 | 22.69 |
| 2 | 79 | 23.58 |
| 3 | 99 | 29.55 |
| 4 | 47 | 14.03 |
| **Most frequent combinations** |  |  |
| Nutrition + psychological status | 23 | n/a |
| Appetite + nutrition + psychological status | 21 | n/a |
| All four core categories | 17 | n/a |
| Reduced body aches only | 17 | n/a |
| Appetite + nutrition | 12 | n/a |

*Note: Analyses are based on the 335 respondents with categorizable descriptions. The number of core categories counts how many of the four predefined core categories each respondent described; zero indicates that none of these four categories was recorded, not necessarily that the respondent reported no improvement of any kind. Combination counts refer to the specific combinations listed and are not mutually exclusive across all possible combinations. n/a indicates that a percentage was not presented for the listed combinations.*

### 3.7 Factors Associated with Reported QOL Improvement

None of the seven demographic variables examined was associated with reported QOL improvement after correction for multiple testing (all adjusted p ≥ 0.420; Table 11). Among seven clinical variables, three reached significance: recorded cancer type (adjusted p = 0.000502), time since diagnosis (p = 0.00258) and duration of medical treatment (p = 0.000502). Cancer stage was not associated, whether grouped (p = 0.539) or detailed (p = 0.0906). The cancer-type result requires caution because 84.09% of expected cell counts fell below five, and the test was therefore run as a conditional permutation test (permutation chi-square 103.830, Cramér’s V = 0.586, bias-corrected V = 0.449). Respondents reporting improvement were, on average, closer to diagnosis (mean 8.63 versus 14.43 months) and earlier in treatment (7.49 versus 12.12 months) than those reporting none. Recommendation intensity was also associated with reported QOL improvement in the corresponding analysis (adjusted p = 0.0344); this indicates an association between the two self-reported measures, not a causal or directional relationship.

**Table 11.** Variables tested for association with reported QOL improvement.

| **Variable** | **Adjusted p** | **Result** |
|---|---|---|
| **Demographic** |  |  |
| Province, age group, gender, ethnicity | 0.488 | Not significant |
| Family income, buying role | 0.556 | Not significant |
| Marital status | 0.420 | Not significant |
| **Clinical** |  |  |
| Recorded cancer type | 0.000502 | Significant |
| Time since diagnosis | 0.00258 | Significant |
| Duration of medical treatment | 0.000502 | Significant |
| Cancer stage, grouped | 0.539 | Not significant |
| Cancer stage, detailed | 0.0906 | Not significant |
| Conventional treatment status | 0.627 | Not significant |
| Age at diagnosis | 0.485 | Not significant |
| **Product-related** |  |  |
| Current usage status | 0.000261 | Significant |
| Usage duration, categorized | 0.0161 | Significant |
| Usage duration, rank comparison | 0.00307 | Significant |
| Usage duration, logistic (OR 1.0663, 95% CI 0.9979-1.1395) | 0.1028 | Not significant |
| Usage duration, modified Poisson (PR 1.00428) | 0.0240 | Significant |
| Purchasing accessibility | 0.00240 | Significant |
| Reported adverse effects | 0.00625 | Significant |
| Recommendation intensity | 0.0344 | Significant |
| Recommendation source | 0.121 | Not significant |
| **Symptom outcomes** |  |  |
| Cancer-related symptom improvement | 0.542 | Not significant |
| Treatment-related symptom improvement | 0.463 | Not significant |
| Four-level combined symptom profile | 0.1143 | Not significant |

*Note: This table summarizes tests of association between reported QOL improvement and demographic, clinical, product-related and symptom-outcome variables. Adjusted p-values are reported after correction for multiple testing; the “Result” column indicates whether the adjusted p-value met the study’s statistical significance threshold. OR denotes odds ratio and PR denotes prevalence ratio. The table is a summary of statistical associations, not evidence of causal effects. The different duration rows represent distinct analytical approaches and should not be treated as interchangeable estimates.*

Reported improvement was more frequent among current users (127 of 134, 94.78%) than past users (209 of 260, 80.38%; χ² = 14.589, adjusted p = 0.000261, Cramér’s V = 0.192), and among respondents who found the product easy to purchase (170 of 185, 91.89%) than among those who did not (170 of 215, 79.07%; adjusted p = 0.00240). Respondents reporting adverse effects were less likely to report improvement (8 of 14, 57.14%) than those reporting none (332 of 386, 86.01%; adjusted p = 0.00625).

Four analytical approaches were used to examine the relationship between usage duration and reported QOL improvement, and they produced partially divergent results. Categorically, the proportion reporting QOL improvement increased from 50.00% among respondents using the product for less than one month to 74.63% at one to three months, 84.29% at more than three to six months and 92.31% at more than six to twelve months, before being 91.18% among those reporting more than twelve months of use (adjusted p = 0.0161). In a rank-based comparison of continuous duration, respondents reporting improvement had used the product for longer than those reporting no improvement (median 6 versus 5 months; Mann-Whitney U = 7,700.5, adjusted p = 0.00307). In logistic regression, however, the crude odds ratio per additional month was 1.0663 (95% CI 0.9979-1.1395; adjusted p = 0.1028), which did not provide statistically significant evidence of an association. Modified Poisson regression identified a small positive adjusted prevalence association (PR = 1.00428 per month, 95% CI 1.00114-1.00743, adjusted p = 0.0240). These analyses estimate different quantities and should not be interpreted as interchangeable evidence of a duration-dependent effect.

Reported QOL improvement did not differ significantly by symptom outcome. Among respondents reporting cancer-related symptom improvement, 120 of 142 (84.51%) reported improved QOL, compared with 131 of 160 (81.88%) among those reporting none (χ² = 0.371, adjusted p = 0.542, Cramér’s V = 0.035). The corresponding figures for treatment-related symptoms were 146 of 172 (84.88%) and 99 of 122 (81.15%; adjusted p = 0.463). Both comparisons sit close to the overall improvement proportion of 85.00%. Classifying respondents by the four-level combined symptom profile rather than by either binary outcome moved the association closer to significance without reaching it (adjusted p = 0.1143). Reported improvement was, by contrast, strongly associated with the other self-reported experience measures: higher overall product rating (median 8 versus 7; Mann-Whitney U = 6,702, adjusted p < 0.001, rank-biserial -0.308), willingness to continue (χ² = 30.252, adjusted p < 0.001, V = 0.275) and willingness to recommend (χ² = 27.003, adjusted p < 0.001, V = 0.260).

### 3.8 Source of Recommendation

Family members were the most frequently reported source of recommendation (162 of 398, 40.70%), followed by the respondent’s own decision (149, 37.44%), other unspecified sources (64, 16.08%) and doctors (23, 5.78%). Family recommendations therefore outnumbered doctor recommendations by approximately seven to one. Classified broadly, 249 of 398 respondents (62.56%) identified a source other than themselves; restricted to clearly specified external sources, 185 of 334 (55.39%) named either a family member or a doctor.

Recommendation source was significantly associated with every adoption-related variable tested, but with no outcome variable (Table 12). Prior awareness of the product and its brand name differed most strongly across sources (χ² = 63.368, adjusted p < 0.001, Cramér’s V = 0.399), followed by willingness to start using the product (χ² = 42.967, adjusted p < 0.001, V = 0.329), perceived purchasing accessibility (χ² = 24.767, adjusted p < 0.001, V = 0.249), current product usage (χ² = 18.101, adjusted p = 0.00126, V = 0.215) and willingness to recommend to others (χ² = 10.371, adjusted p = 0.0376, V = 0.161). By contrast, reported QOL improvement did not differ significantly across sources (adjusted p = 0.121), nor did cancer-related symptom improvement (p = 0.261), treatment-related symptom improvement (p = 0.547), overall satisfaction (p = 0.098), usage duration (p = 0.126), willingness to continue (p = 0.121) or recommendation intensity (p = 0.173). In sensitivity analyses removing the undefined “other” category, only the association with prior brand awareness persisted.

**Table 12.**
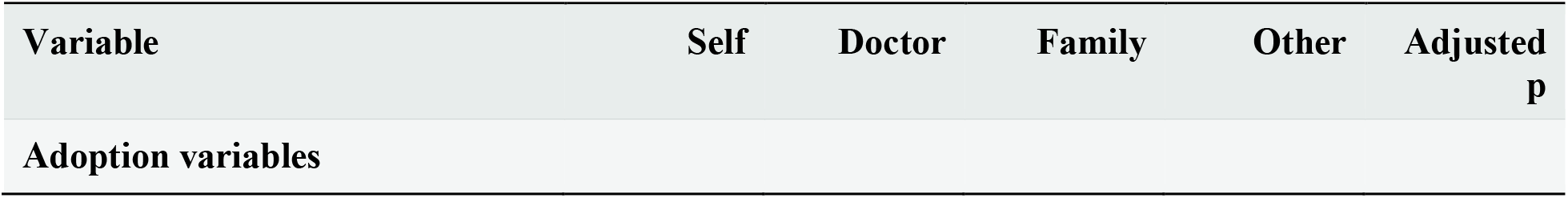
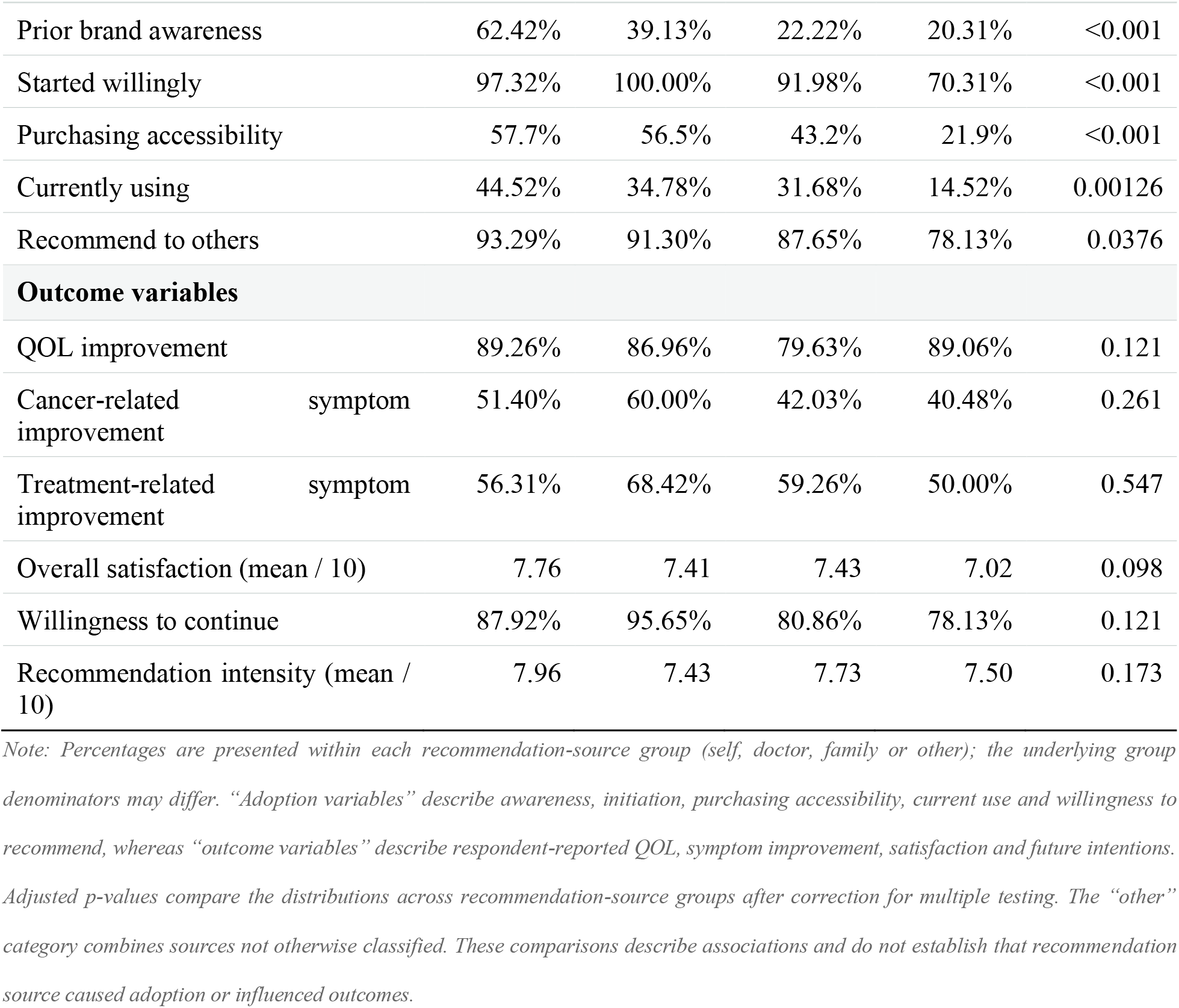
Recommendation source and adoption and outcome variables.

### 3.9 Willingness to Recommend to Others

Three hundred and fifty-three of 400 respondents (88.25%, 95% CI 84.72-91.05) reported willingness to recommend the product to others. Among these 353 respondents, the mean conditional recommendation intensity was 7.77 out of 10 (median 8, IQR 7-9). Willingness to recommend was higher among respondents reporting QOL improvement (312 of 340, 91.76%) than among those not reporting improvement (41 of 60, 68.33%; χ² = 27.003, adjusted p < 0.001, Cramér’s V = 0.260, OR = 5.164). Descriptively, willingness to recommend was higher among respondents with early-stage disease (174 of 184, 94.6%) than among those with late-stage disease (30 of 44, 68.2%). Respondents willing to recommend reported longer product-use duration than those unwilling (mean 8.29 versus 4.40 months; median 6 versus 3 months; adjusted p < 0.001). Overall product ratings were also higher among respondents willing to recommend than among those unwilling (mean 7.79 versus 4.98; Mann-Whitney U = 2,202.5, adjusted p < 0.001, rank-biserial correlation = -0.716). Willingness to continue was associated with willingness to recommend (χ² = 32.596, adjusted p < 0.001, Cramér’s V = 0.285). These findings describe associations between self-reported experiences and recommendation intentions; they do not establish product efficacy or justify clinical recommendations.

## 4. Discussion

This survey recorded the self-reported experiences of 400 people who used a nutraceutical and had a history of cancer treatment. Among the 309 respondents with available treatment-status information, 97.4% had commenced conventional cancer treatment; however, the survey information reported here does not establish whether conventional treatment and Vernolac use occurred concurrently. Within this product-user sample, 85.00% reported improvement in QOL, 58.50% reported improvement in treatment-related symptoms and 47.02% reported improvement in cancer-related symptoms. Concurrent use of complementary approaches is common in oncology worldwide. A systematic review of complementary and alternative medicine use in cancer placed the pooled prevalence at 51%, with use more frequent among younger, female, better-educated and higher-earning patients [27]. A meta-analysis across Australia, Canada, Europe, New Zealand and the United States reported a combined prevalence of 40% for current use [28], compared with 31.4% across 26 surveys from 13 countries in a previous review [27] and 35.9% in a survey conducted across 14 European countries [29]. A nationally representative survey of 3,118 people with a history of cancer in the United States placed use at 33.3% [15], while 26% of patients in a Swedish survey of 755 cancer patients attending hospital oncology units reported CAM use after cancer diagnosis [30]. The only previous survey of Sri Lankan cancer patients reported a considerably higher figure, with 67.4% of 500 patients using one or more traditional or complementary therapies alongside biomedicine [16]. The present sample differs from all of these in one important respect. It was drawn from users of a single product rather than from a clinic population, so it describes what users report rather than how many patients use such products, and the proportions discussed below should be read on that basis.

The clearest finding was that treatment-related symptom improvement was reported significantly more often than cancer-related symptom improvement by the same individuals, a difference of 10.20 percentage points (bootstrap 95% CI 4.08 to 16.67) with a matched odds ratio of 1.909 (95% CI 1.234 to 3.004). This direction is consistent with evidence from some studies of complementary interventions used in supportive oncology, particularly those investigating treatment-related symptoms. For example, a double-blind randomized placebo-controlled trial of standardized ginger extract given alongside standard antiemetic therapy reported improvements in nausea-related quality of life (p = 0.029), global QOL (p = 0.015) and fatigue (p = 0.006) during the first cycle of chemotherapy [31]. However, this evidence relates to a specific intervention and cannot be extrapolated to the Vernolac formulation. Similarly, a Phase I study of thymoquinone, a phytochemical found in *N. sativa*, one of the botanical ingredients in Vernolac, provided preliminary human safety information but did not demonstrate anticancer responses in patients with advanced refractory malignant disease [32]. The present findings should therefore be interpreted as a pattern of self-reported supportive experiences rather than evidence of an antineoplastic effect.

The paired analysis provides evidence that respondents reported treatment-related symptom improvement more frequently than cancer-related symptom improvement. As both outcomes were assessed within the same individuals, McNemar’s exact test was used to compare the discordant responses. Among the 96 respondents reporting improvement in only one domain, 63 reported improvement in treatment-related symptoms, whereas 33 reported improvements in cancer-related symptoms. This difference was statistically significant (matched odds ratio 1.909, 95% CI 1.234-3.004; exact McNemar p = 0.002879). Although the paired design accounts for the within-participant structure of the comparison, it does not eliminate potential reporting biases, including recall bias, social desirability and differences in the interpretation of the two symptom domains. Consequently, the findings indicate a difference in reported experiences rather than establishing that the observed pattern is independent of response bias.

The same ordering appeared within every treatment-modality subgroup. Treatment-related improvement was reported by 71.51% of respondents who reported surgery, 65.31% of those who reported radiotherapy and 51.61% of those who reported chemotherapy, with cancer-related improvement lower in each subgroup. These are descriptive subgroup comparisons: treatment timing, treatment combinations, baseline symptom burden and the temporal relationship between each modality and Vernolac use were not established. The lower reported proportion in the chemotherapy subgroup should therefore not be attributed specifically to greater or more prolonged treatment toxicity. Comparable work indicates that patients with greater symptom burden may be more likely to use complementary products. Among Malaysian breast cancer patients undergoing chemotherapy, users of complementary medicine reported significantly higher systemic therapy side-effect scores than non-users (41.34 versus 37.22, p = 0.04) and higher breast symptom scores (15.76 versus 11.08, p = 0.02), although CAM use was not significantly associated with higher global QOL scores. These findings suggest that CAM use may coexist with greater symptom burden, but do not establish that symptom burden caused patients to seek CAM [5].

The two symptom outcomes were associated without being interchangeable. Among respondents reporting cancer-related improvement, 76.76% also reported treatment-related improvement, compared with 41.45% of those reporting none (odds ratio 4.67, 95% CI 2.81 to 7.74; prevalence ratio 1.852). Agreement was nonetheless partial, with observed concordance of 67.35% and a Cohen’s kappa of 0.351. These statistics indicate that the two self-reported outcomes were related but not identical; they do not establish that respondents consistently or accurately distinguished symptoms attributable to the disease from symptoms attributable to treatment. The paired difference should therefore be interpreted as a difference in reported experiences, with the possibility of recall, interpretation and other reporting biases retained.

Reported improvement varied across categories of duration of use, reaching a maximum in the three-to-six-month category and declining thereafter in both symptom domains (adjusted p = 0.0059 for cancer-related symptoms and p = 0.0004 for treatment-related symptoms, with Cramér’s V of 0.228 and 0.428, respectively). Two qualifications apply. Very few respondents occupied the shortest and longest categories, so estimates at the extremes are imprecise. More importantly, when duration was analyzed as a continuous variable, the association did not reach significance in either domain (Mann-Whitney U = 12,297.5 and 11,144.0, both adjusted p = 0.3559). Categorizing a continuous variable can create apparent thresholds that are not supported by the underlying data; the divergence between the categorical and continuous analyses should therefore be interpreted cautiously [33]. The observed pattern may also reflect differences between duration groups, including variation in treatment history, baseline symptom burden and reasons for continuing or discontinuing product use. As these factors were not fully established, the findings do not demonstrate a duration-dependent response or identify an optimal period of use.

Non-specific effects are relevant when interpreting patient-reported outcomes in supportive oncology. In a randomized trial involving cancer survivors who had completed treatment, open-label placebo was associated with improvements in fatigue severity and fatigue-related QOL [34]. A subsequent randomized trial in patients with advanced cancer also reported improvement in cancer-related fatigue following open-label placebo, with a mean FACIT-F change of 6.6 compared with 2.1 after a waitlist control at day 8 (p = .016) [35]. These trials demonstrate that improvements in patient-reported outcomes can occur in supportive oncology settings even when participants receive an intervention without an active pharmacological ingredient. This highlights the potential contribution of contextual and other non-specific effects to patient-reported outcomes. Accordingly, the 85.00% QOL improvement reported in the present survey cannot be attributed specifically to Vernolac, particularly in the absence of a control group and a validated QOL assessment.

The comparison between initial expectations and subsequently reported outcomes revealed a different descriptive pattern across the two symptom domains. Although management of cancer-related symptoms was the most frequently reported expectation at initiation (71.65%), subsequent improvement in this domain was reported by 47.02% of respondents. In contrast, treatment-related symptom improvement was reported by 58.50%, compared with an initial expectation of 44.07%. Surveys investigating the reasons for complementary and traditional medicine use among cancer patients have similarly identified expectations related to influencing the disease itself. Among Sri Lankan cancer patients using traditional or complementary therapies, 95.0% identified the belief that these therapies could cure their cancer as their main reason for use [16]. A systematic review also identified influencing the cancer and improving general health, alongside managing complications of cancer or its treatment, as important reasons for complementary medicine use [13]. Nevertheless, the differences observed in the present study should be interpreted cautiously because the denominators differed between the expectation and outcome measures. These comparisons therefore do not establish individual-level expectation fulfilment or exclude the influence of expectancy effects and other reporting biases.

Among the categories respondents selected, improved nutritional status (55.82%) and improved appetite (49.85%) were the second and third most frequent. These findings concern domains associated with a documented burden in oncology. In the PreMiO study of 1,952 patients attending a first medical oncology visit, 51% already had nutritional impairment, more than 40% were experiencing anorexia and 64% had lost weight in the preceding six months [36]. Anorexia is present in 15% to 25% of patients at diagnosis, was reported by 26% of patients receiving chemotherapy, and may be exacerbated by treatment-related changes in taste and smell, nausea and vomiting [37]. Appetite and nutritional difficulties therefore represent important supportive-care concerns in oncology. The frequency with which respondents selected these categories warrants further investigation, although the present survey cannot establish whether objective nutritional status or dietary intake improved. The categories record the improvements respondents selected, not clinical status established independently, and nutritional status was not assessed by weight, dietary records or laboratory measures. These findings indicate the value of further investigation using validated appetite measures and dietary assessment.

Improved psychological status was the single most frequently selected category (61.19%), which might suggest that the reported benefit was mainly affective. Three features of the data complicate that interpretation. Each of the three physical categories was selected by close to half of respondents: improved nutritional status 55.82%, improved appetite 49.85% and reduced body aches 47.76%. Improved psychological status was frequently reported alongside one or more physical improvement categories; of the five most frequently recorded combinations, three paired psychological improvement with improved nutritional status or improved appetite, and none consisted of psychological improvement alone. Seventeen respondents selected reduced body aches by itself. Most respondents selected several categories at once, with 67.16% selecting at least two and the most frequently recorded count being three of the four. Overall product ratings also rose with the number of symptom domains reported as improved (adjusted p = 0.0001). This association is compatible with a relationship between the breadth of reported improvement and product rating. However, it does not rule out a general favorable-response tendency or other sources of reporting bias.

Reported QOL improvement was not significantly associated with either symptom outcome. Among respondents reporting cancer-related symptom improvement, 84.51% reported improved QOL, compared with 81.88% of those reporting none (adjusted p = 0.542); the corresponding figures for treatment-related symptoms were 84.88% and 81.15% (adjusted p = 0.463). These null comparisons should not be interpreted as evidence of equivalence. The QOL outcome was a binary respondent-reported measure, and its high overall prevalence (85.00%) may limit its ability to discriminate between groups. Reported QOL improvement was associated with higher overall product rating (Mann-Whitney U = 6,702, adjusted p < 0.001, rank-biserial -0.308), willingness to continue (adjusted p < 0.001) and willingness to recommend (adjusted p < 0.001). These associations may reflect overlapping aspects of respondents’ overall product experience; they do not establish that the survey item measured global health-related quality of life or that Vernolac caused an improvement in it.

Family members were the most frequently reported source of recommendation (40.70%), followed by the respondent’s own decision (37.44%), other unspecified sources (16.08%) and doctors (5.78%), so family recommendations outnumbered doctor recommendations by approximately seven to one. This distribution matches the international pattern closely. In a European survey across 14 countries, friends were the most common source of information (56.5%), followed by family (29.1%) and the media (28.4%), with physicians accounting for 18.6% and nurses 3% [29]. German breast cancer patients relied mainly on family and friends (49%), their general practitioner (40%) and the media (39%), and a quarter of those who had not discussed CAM in oncology care gave as the reason that nobody had asked them [38]. In a nationally representative United States survey, 29.3% of patients using complementary medicine had not disclosed it to their physician, most commonly because the physician did not ask (57.4%) or because they did not think the physician needed to know (47.4%) [15]. Among Ethiopian patients receiving chemotherapy, only 20.8% had discussed their use with a doctor [39]. Previous studies have also highlighted the importance of information sources outside conventional healthcare settings and limited patient-provider communication regarding CAM use. However, these studies assessed information sources or disclosure rather than the source of product recommendation, and their findings are therefore contextual rather than directly comparable with the present survey [15,29,30,38,39]. In Sri Lanka specifically, the strongest reason patients gave for not using traditional or complementary therapies was advice from their doctor [16], which suggests that physicians influence these decisions in more than one way. In the Swedish survey, 58% thought cancer care providers should be able to discuss these modalities and 54% that they should consider them [30]. Adoption shaped by the surrounding social network is consistent with theories of planned behavior, since subjective norms formed by family and community enter the intention to act alongside attitudes and perceived control [40]. In the present data, recommendation source was associated with several adoption measures but not with the measured outcome variables. This pattern does not demonstrate that social influence or reporting bias was absent; the cross-sectional, self-reported design cannot establish that recommendation source had no influence on subsequent reporting.

Adverse effects of any kind were reported by 14 respondents (3.50%), and respondents reporting them were less likely to report improvement (57.14% versus 86.01%, adjusted p = 0.00625). This survey finding should not be treated as an estimate of the product’s clinical safety. The questionnaire recorded respondent-reported adverse effects, but the information presented here does not establish their nature, severity, duration, timing, clinical significance or relationship to the product. In Wistar rats, a single oral dose of 2,000 mg/kg produced no mortality and no treatment-related histopathological lesions; however, elevated serum AST and ALT were reported in male rats after acute dosing. In the 28-day repeat-dose study at 165, 330 and 660 mg/kg/day, no significant differences in organ weights or treatment-related histopathological findings were reported in the liver, spleen, kidney, lung, heart or brain. An isolated reduction in eosinophil counts was observed in male rats, although it was not accompanied by other evidence of systemic toxicity [19]. In the phase I study of thymoquinone cited above, no side effects were reported across doses from 75 mg/day to 2,600 mg/day [32]. These preclinical and early-phase findings provide context but cannot establish safety in people using the complete formulation alongside cancer treatment. The survey also cannot determine whether people who discontinued use because of an adverse experience were less likely to be represented. A further concern is the potential for interactions with anticancer therapy; however, the present data do not establish that conventional treatment and Vernolac were being taken concurrently. A systematic review of supplement use in cancer found that 433 of 806 patients surveyed (53.7%) were taking combinations of supplements and drugs, with 167 incidents of potential risk identified in 60 patients (13.9%); no adverse events were reported in those studies, and the authors judged that the risk potential of some supplements may have been over-estimated [41]. The practical obstacle is detection rather than frequency, since almost a third of users in the United States survey had not told their physician [15].

The constituents of this formulation have documented activity in laboratory systems. A supercritical carbon dioxide extract showed selective antiproliferative activity against cancer stem cell-like NTERA-2 cl.D1 cells, inducing apoptosis and oxidative stress while sparing non-cancerous cells [17], and an integrative network pharmacology study with in vitro validation reported antiproliferative activity at 24 hours against Caco-2 (IC_50_ = 173.2 µg/mL), MCF-7 (IC_50_ = 124.5 µg/mL) and NTERA-2 cl.D1 (IC_50_ = 61.5 µg/mL) cells, against an IC_50_ of 1,075 µg/mL in the non-cancerous MCF-10A line [27]. This establishes biological plausibility; it does not establish clinical effect, and the distance between the two is considerable. The phase I thymoquinone study found no anticancer responses in patients despite extensive preclinical support for that compound [32]. The present survey tested neither antineoplastic activity nor any mechanism, and nothing in its design permits such an inference. What it does show is a pattern of reported experiences that may be consistent with a supportive role alongside conventional treatment, rather than demonstrating an antineoplastic effect. Nevertheless, the possibility of contextual influences and general favorable-response tendencies cannot be excluded.

## 5. Conclusion

This study explored the self-reported experiences of 400 individuals with a history of cancer treatment who used Vernolac, a polyherbal nutraceutical with reported anticancer properties. Overall, respondents reported favorable experiences, particularly in relation to QOL, with 85.00% reporting improvement. Improvements in treatment-related symptoms were also reported more frequently than improvements in cancer-related symptoms, suggesting a potentially relevant role in addressing the supportive care needs of people undergoing cancer treatment. Considering these findings alongside the reported biological properties of the formulation’s constituents, Vernolac warrants further investigation as a potential supportive nutraceutical adjunct to conventional cancer treatment. Further controlled clinical studies are necessary to establish its contribution to QOL, symptom management and potential antineoplastic effects.

## Data Availability

All data produced in the present work are contained in the manuscript

